# Spatio-temporal analysis for identification of urban hotspots of dengue transmission in Bengaluru, India: a retrospective study

**DOI:** 10.64898/2026.12.06.26369746

**Authors:** Souvik Chakraborty, Farah Ishtiaq

**Affiliations:** Tata Institute for Genetics and Society, New InStem Building, GKVK Post, Bengaluru, India

**Keywords:** Bengaluru, Dengue hotspots, One Health, Spatio-temporal clustering, Spatial autocorrelation

## Abstract

**Background:** Seasonal climate variability and intra-urban heterogeneity are reshaping mosquito-borne disease transmission in rapidly urbanising cities. Dengue and other mosquito-borne febrile illnesses impose substantial health and economic burdens in low-resource settings. Bengaluru reports the highest dengue burden in southern India, yet limited fine-scale data constrain identification of transmission zones. Understanding how seasonal climate patterns interact with intra-urban ecological and socio-demographic variability is therefore essential for science-based hotspot identification and targeted, location-specific vector control.

**Methods:** We used two complementary approaches to identify high-risk zones, drawing on 19,923 dengue cases reported over four years (2016–2019) at ward level and aggregated by seasonal quarter: (i) space–time scan statistics and (ii) spatial autocorrelation methods — Global Moran’s I, Local Indicators of Spatial Association, and Getis-Ord Gi*.

**Results:** Despite inter-annual variability, dengue distribution remained both temporally structured and spatially concentrated within a small subset of wards in the central-eastern and south-eastern areas of the city, while peripheral wards showed only transient activity. Using a multi-validation approach, we identified spatial and temporal clustering of dengue risk by seasonal quarter, including persistence during low-transmission and non-seasonal periods.

**Conclusions:** Hotspot wards could be prioritised for year-round dengue surveillance and targeted *Aedes* control. Our findings support a shift from city-wide reactive surveillance to spatially focused strategies aimed at preventing broader urban spread.

## 1. Introduction

Dengue virus (DENV) is a classic example of an arthropod-borne zoonotic pathogen in which accidental spillovers from the sylvatic transmission cycle and subsequent viral adaptation to human hosts contributed to the emergence of urban epidemics [1,2]. Many arboviruses have originated from sylvatic (forest) transmission cycles involving wild vertebrate hosts and forest-dwelling mosquitoes [3,4]. For dengue, chikungunya, Zika, and yellow fever viruses, sylvatic cycles involving non-human primates and forest-dwelling mosquitoes continue to exist in several regions [2]. Over time, mosquito species, particularly *Aedes aegypti*, adapted from forest habitats to human-dominated environments. This ecological shift was shaped by the ‘Human Specialization Syndrome’, characterized by an abundance of human-created artificial water containers, dense human populations, and urban infrastructure [5], thereby facilitating efficient transmission of dengue in urban areas. With an increase in urbanization and degradation of forest habitat, the connectivity with human populations has further altered the dengue ecology and expansion of the disease in new environments. Given the complex interactions between environmental change, mosquito ecology, human behaviour, and viral transmission, dengue surveillance and control require a strong One Health approach. Effective outbreak prediction and vector control strategies must account for year-round and often subclinical transmission with a particular focus on identifying persistent hotspots and high-risk ecological settings.

Identifying high-risk areas and their associations with contextual factors (e.g. population density, socioeconomic status, degree of urbanicity) is central to timely public health response, allocation of resources and enables the application of appropriate and specific intervention strategies [6,7]. SaTScan (*Space and Time Scan Statistics*), proposed by Kulldorf, has been applied to a wide variety of epidemiological studies of cluster detection [8,9]. SaTScan can detect increased disease activity without a priori specification of time, geographic location, or size. It has successfully identified clusters of enteric [10–12], respiratory [13–15], communicable diseases [16,17] and of antimicrobial-resistant infections [18,19] using diverse datasets from worldwide. Specifically, for dengue and other arboviruses, SaTScan along with complementary autocorrelation methods (e.g., LISA or Getis-Ord G_i_*) has helped to identify and to characterize areas of persistent transmission, and emerging hotspots [20–24].

For vector-borne diseases, understanding spatial heterogeneity in mosquito abundance and disease transmission has been shown to be an important determinant in disease risk and prevention strategies [25,26]. In Mozambique, with a mean population density of 2,737 per km^2^, the risk of malaria was 6.2 times higher for individuals living less than 200 meters from breeding sites than for individuals living 500 meters or more away from them [27]. However, collecting mosquito abundance data across diverse spatial scales is often logistically and economically challenging. For dengue, traditional entomological surveillance for *Aedes* species is based on periodic inspection of larvae and pupae in domestic breeding sites as a measure of infestation index (e.g., container index, house index, pupal index Breteau index) which is often is reactive - intensified only during outbreaks rather than maintained as year-round surveillance.

Furthermore, larval density has proven to be a poor indicator of adult mosquito population [28–30]. Therefore, in the absence of reliable vector data, dengue modelling typically relies on mechanistic climate-driven approaches and time-series analysis of human cases [31]. However, several limitations exist for spatio-temporal, retrospective, and forecasting analyses based on case data. These include concerns regarding the quality, volume, and type of available data, such as a lack of detailed line lists (often only aggregate data is available), information on reporting rates, or serotype data. For example, in India, aggregated estimates at the state or district level frequently obscure micro-level risk factors like local temperature variations, population density, socio-economic drivers (e.g., sanitation, water supply), and neighborhood-level herd immunity. This can lead policymakers to overlook critical transmission hotspots [32]. While identifying large dengue clusters (e.g., with a radius over 200 km) is useful for associating disease patterns with climate zones at state or national levels [33–36], geo-coded line lists offer the potential for fine-scale geospatial analyses. Such analyses can reveal disease associations with human pressure and bridge landscape ecology (infrastructure and mobility) with urban science, enabling a more effective response to the threat of mosquito-borne diseases [37,38]. The core clusters encompassing administrative units are of greater practical interest - for both research and policy, as these represent statistically valid, homogeneous regions of extreme risk at a finer, actionable scale.

In a rapidly urbanizing city such as Bengaluru, the key public health challenge is not only understanding when dengue transmission increases but also distinguishing where transmission risk consistently concentrates within the city. Dengue risk in Bengaluru is highly heterogeneous, shaped by differences in population density, water storage practices, urban infrastructure, vegetation, construction activity, and microclimatic conditions across wards and neighbourhoods [39]. Determining whether high-risk areas remain stable or shift across seasons and years is critical for improving outbreak preparedness and response. Identifying wards (administrative units) or neighbourhoods that repeatedly contribute disproportionately to dengue burden, as well as emerging or episodic hotspot zones, can support more targeted, timely, and cost-effective vector surveillance and control strategies. Such spatial prioritization is especially important within Bengaluru’s ward-based urban governance framework, where localized public health interventions, resource allocation, and vector control operations can be implemented more efficiently at finer spatial scales. In this study, using 2016-2019 dengue case data, we examined the spatiotemporal distribution of dengue cases in Bengaluru to address the following questions:

1. How does the dengue spatial and temporal distribution of dengue vary in Bengaluru, and which areas consistently report high dengue case burden.
2. How robust are dengue hotspots across different spatial analytical approaches?

## 2. Methods

### 2.1 Study Area

Bengaluru city (12°58′44″N, 77°35′30″E), Karnataka, India, is a densely populated (current estimation approximately 14 million inhabitants) city at an elevation of ∼900 m above mean sea level, comprises a heterogeneous landscape including densely built residential zones, commercial and industrial areas, peri-urban settlements, plantations, lakes, and open or barren lands. Bengaluru civic body, Bruhat Bengaluru Mahanagara Palike (BBMP) has administratively divided Bengaluru into 198 administrative units (wards) (revised as 243 wards since 2024). Bengaluru experiences a semi-arid climate, with mean temperature between ∼18°C to 34°C, and the southwest monsoon season from June to September, accounting for ∼60% of the annual rainfall (∼820 mm) and retreating northeast monsoon from October to December. Dry season typically extends from January to May, although localized thunderstorms occur between March and May, which often trigger early emergence of *Aedes* mosquitoes. Dengue is a notifiable communicable disease in India. Bengaluru has the highest dengue burden in Southern India and experiences year-round transmission of all four DENV serotypes [40], facilitated by *Aedes aegypti* and *Aedes albopictus* infestations. In India, routine diagnosis of DENV and CHIKV is based on serological methods for non-structural Protein 1 (NS1) antigen and Immunoglobulin M (IgM) and Immunoglobin G (IgG) levels, respectively. Patients suspected of dengue fever after 6 days are usually tested using IgM and IgG antibodies. However, reliance on ELISA-based testing often underestimates disease prevalence [41]. We conducted a spatial analysis of ELISA-confirmed dengue cases reported in urban Bengaluru between 2016 and 2019, as collated by the BBMP. All analyses and visualisations were performed in R (version 4.5.2) using the packages listed in sections below.

### 2.2 Temporal pattern of dengue outbreak

We used the Seasonal Autoregressive Integrated Moving Average (SARIMA) method, based on the Box-Jenkins approach [42], to model dengue seasonality from January 2016 to December 2019. Prior to SARIMA modeling, the time series data, we applied Seasonal and Trend Decomposition (STL using LOESS), which confirmed the presence of annual periodicity [43,44]. To identify the optimal SARIMA model, we evaluated different parameter configurations using an automated grid search and selected the best model based on Akaike Information Criterion and Root Mean Squared Error (RMSE) [45]. Model adequacy was assessed by using Ljung-Box statistics with *p* > 0.05 [46,47]. Dengue cases (2016–2019) and SARIMA-predicted cases for 2020 were aggregated into quarterly periods, chosen so that cases fall into four seasonal quarters broadly corresponding to biologically and climatologically meaningful phases of dengue transmission each year: Q1 (January–March), Q2 (April–June), Q3 (July–September) and Q4 (October–December). Time-series data processing and SARIMA modeling were conducted using the *dplyr*, *tsibble*, *feasts*, and *forecast* packages in R.

### 2.3 Spatial-temporal pattern of dengue cluster analysis

We geocoded the case data using Google API obtaining an accuracy of 99.98 % at the house or street levels. The geocoded cases were then joined with the shapefile of 198 wards (GeoJSON and shapefiles; source: https://github.com/datameet/Municipal_Spatial_Data/blob/master/Bengaluru/BBMP_oldWards.geojson) to obtain the count of the number of cases per ward (administrative unit). Cases reported outside BBMP boundaries (12,212) were excluded from further analysis. Due to outdated census data (last census was conducted in 2011), we avoided using incidence based on an unreliable measure of population at risk. Furthermore, maps of raw rates can show erratic fluctuation among adjacent geographical units, often caused by “small number problem” [48] which can lead to less reliable rates. To enable meaningful comparison across different-sized wards with varying population density, we calculated z-scores as our goal was to respond to areas that have a significant burden of cases (not incidence) [49–50]. We calculated the z-score values for each time period (yearly quarters) by standardizing case data using equation 1 where *x* is the number of cases in a ward, μ the mean case count for the ward, and σ the standard deviation of case counts for the city.

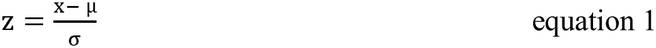

We explored dengue occurrence (cases) by year and seasonal quarters to identify high-burden areas in the city. First, we conducted a retrospective Kulldorff’s space–time scan using the discrete Poisson model in SaTScan (version 10.3) to detect dengue clusters with high rates over from 2016-2019 [8]. Subsequently, to identify the location, size, and severity of dengue cases quarterly for each year, a retrospective Kulldorff’s Poisson-based purely spatial scan was conducted. The discrete Poisson model was used with the assumption that the number of dengue cases at each location was Poisson distributed with a known population at risk. Briefly, to execute this analysis, SaTScan input files included: (i) a case file with ward-level dengue case counts, (ii) a population file with ward-level population data to control for population at risk, and (iii) a Latitude/Longitude coordinate file representing ward centroids. Using ward-level population data, we controlled for the population at risk, which enabled us to identify true hotspots with high disease rates and estimate the relative risk within detected clusters [51–53]. The analysis employed a circular scanning window with a time precision of each quarter to test for spatial clustering, comparing cases at each location with a neighbouring centroid within a variable window.

We ran 20 sets of analyses for each yearly quarter and for the combined study period (2016-2019 using various scenarios of population at risk (15%, 25%, and 50%) and the geographic size of the cluster (1km, 2.5km, and 5 km). As expected, larger scan windows and higher population (at-risk) thresholds yielded fewer and spatially extensive clusters, which obscured localized transmission scenarios [54, 55]. Therefore, we constrained clusters with the maximum spatial cluster size at a 2.5 km radius and set the population-at-risk threshold at 25% of the total population studied. Given that wards (administrative unit) have an average spatial size of approximately 2-3 km; this setting facilitates direct action translated into targeted wards. The statistical significance of detected clusters was analyzed using Monte Carlo testing with 999 replications, and ‘non-overlapping clusters’ were selected for identification of SaTScan clusters [53]. To visualize seasonal transmission patterns (quarterly and combined study period) of the identified clusters (*p* < 0.05), we reported the Relative Risk (RR), which compares dengue risk inside a cluster to the surrounding area, and the Log-Likelihood Ratio (LLR), which evaluates the statistical strength and likelihood of each cluster in a specific location. Clusters were mapped using *sf* and *spdep* package for spatial vector handling, *tidyverse* for data streamlining, and *ggplot2* for graphics construction.

### 2.4 Spatial autocorrelation methods

To evaluate the spatial patterns of dengue cases, we used spatial autocorrelation analyses based on ward-level z-scores across quarterly and annual timeframes. We employed three types of local autocorrelation analysis, and each method was applied independently to the yearly and quarterly periods.

1. Global Moran’s I statistics [56] were computed to determine if dengue cases were spatially clustered (*I* > 0), dispersed (*I* < 0), or randomly distributed (*I* ≈ 0) across the city.
2. Anselin local Moran’s I [57], also known as Local Indicators of Spatial Association (LISA), was used to identify and visualize spatial patterns (e.g., clustering or dispersion) of high or low values (i.e., hotspots, coldspots) at the city level. Based on the local Moran’s I, we identified five distinct types of spatial autocorrelation.

a. high-high spatial cluster [HH] - spatial units with high values and with similar neighbours (positive spatial autocorrelation).
b. low-low spatial cluster [LL] - units with low values and with similar neighbours (positive spatial autocorrelation).
c. high-low spatial outlier [HL] - units with high values and neighbours with low values (negative spatial autocorrelation).
d. low-high spatial outlier [LH] - units with low values and neighbours with high values (negative spatial autocorrelation).
e. locations with no significant local spatial autocorrelation.

For Global and local Moran’s I analyses, a spatial weights matrix was created based on distance-band weights (based on centroids with a 2.5 km threshold as considered in SaTScan analysis). The spatial weights matrix was row-standardized so that each neighbor weight sums to one, ensuring that the magnitude of spatial autocorrelation estimates is comparable across wards with different numbers of neighbors. Queen contiguity was also used as the most inclusive adjacency definition due to the irregular shape of county boundaries; results were consistent across both weighting schemes.

We determined statistical significance for Global Moran’s and LISA using 999 random permutations, with a *p* ≤ 0.05 considered significant to control Type I errors. LISA typologies and their corresponding significance levels were mapped four distinct categories, i.e., *p* ≤ 0.001, 0.001 < *p* ≤ 0.01, 0.01 < *p* ≤ 0.05, and Not Significant to illustrate varying degrees of spatial clustering confidence.

3. The Getis-Ord G_i_* spatial statistic [58] was performed to identify dengue ‘hotspot’ and ‘coldspot’ areas using a 2.5 km fixed distance-based spatial weights matrix derived from ward polygon centroids. Unlike LISA, which identifies both clusters and spatial outliers, the G_i_* statistic evaluates continuous risk surfaces across the study area by considering the value of each individual ward in relation to neighbors. Statistical significance was evaluated using the standard normal distribution of Getis-Ord G_i_* z-scores, classifying wards into high values, or “hotspots” (significantly higher positive z-score values; z ≥ 1.96, *p* ≤ 0.05), and low values or “coldspots” (significantly lower negative z-score values; z ≤ −1.96, *p* ≤ 0.05) of dengue transmission. Significance thresholds of z-scores were assessed at the 95% (|z| ≥ 1.96) and 99% (|z| ≥ 2.58) confidence levels. Spatial data processing, autocorrelation analyses, and visualization were executed using the *sf*, *dplyr*, *spdep*, and *ggplot2* packages in R.

### 2.5 Validation of methodological strategies for hotspot identification

To measure the performance of methodological strategies (purely spatial versus Getis) for hotspot identification, sensitivity and specificity were calculated [59]. First, Bengaluru wards were assigned a binary score (1 = hotspot, 0 = non-hotspot). We considered Getis-Ord G_i_* results as the reference standard. A confusion matrix was constructed for each quarter, indicating the number of wards that were correctly identified as hotspots (TH, True hotspots) or non-hotspots (TNH, True non-hotspots) and the number of wards that were not correctly identified as hotspots (FH, False hotspots) or non-hotspots (FNH, False non-hotspots) (See Supplementary Table 4).

Sensitivity and specificity were calculated using the following formula:

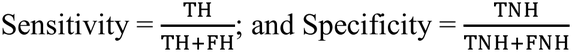

### 2.5 Association between dengue cases and population-level factors

We used mixed effects negative binomial regression models to test for association between dengue cases and population-level factors, such as population density (people/km^2^), ward area (km^2^), and demographic variables (age and gender). Demographic variables (age and gender) and ward-level metrics (ward area and population density) were evaluated in separate models to match their respective observational patterns. Ward-level predictors were aggregated across the wards, while demographic modeling utilized individual line-list records to preserve case-specific age and gender variation. First, we considered standard Poisson Generalised Linear Models (GLM). However, preliminary diagnostics revealed severe overdispersion, which rendered standard Poisson-based GLM inference unreliable. Therefore, Negative Binomial (NB) regression was adopted, as it explicitly models overdispersion through an additional shape parameter (theta) [60] using the *MASS* package.

When population density and area were tested together, non-significant predictor (such as ward area size) were removed using a likelihood ratio test. A natural cubic spline (3 degrees of freedom) was then fit on the remaining predictor(s) using *splines* package to evaluate potential non-linear relationships. Model fit across the linear and spline specifications was compared using Akaike Information Criterion (AIC) values computed using built-in *stats* package, where lower AIC indicated a superior fit.

To assess how dengue distribution relates to demographic characteristics, we tested whether the age and gender profiles of infected people differed significantly between hotspot wards and non-hotspot wards. We classified the hotspot and non-hotspot wards based on Getis spatial statistics (see Supplementary Table 4). Case records at each unique location were aggregated by age group (0-15, 16-30, 31-45, 46-60, and 60+ years), gender (female, male), and geographic area (hotspot vs. non-hotspot) to calculate subgroup case counts. To account for multiple cases from the same house/location, address ID was used as a random intercept (1 | Address_ID). We modeled case counts using a Poisson distribution with a log link, testing both additive and interaction structures across age group, gender, and area type using the *glmmTMB* model. Model selection was guided by the Akaike Information Criterion (AIC) and Likelihood Ratio Tests (LRT). To evaluate the overall statistical significance of individual factors within the selected model, a Wald chi-square test [61] was performed using the *car* package. Based on model selection, marginal predicted case rates and their 95% confidence intervals were derived using estimated marginal means (*emmeans* package) to evaluate vulnerability differences across age intervals and gender.

## 3. Results

During the 2016-2019 period, a total of 32,135 dengue cases were reported in Bengaluru, which includes 19,923 local cases and 12,212 imported cases. There were 3,121 cases in 2016, 6,821 in 2017, 1,253 in 2018 and 8,728 in 2019. Over the 4-years, a seasonality in dengue cases was evident and wards recorded a median cumulative total of 52 dengue cases, spanning from 2 to 886 cases (Figure 1). No wards reported zero dengue cases during the study period. Maps of z - scores by year are shown in Supplementary Figure 1 and its comparison with incidence rate (per 10,000 population) are shown in Supplementary Figure 2.

**Figure 1:**
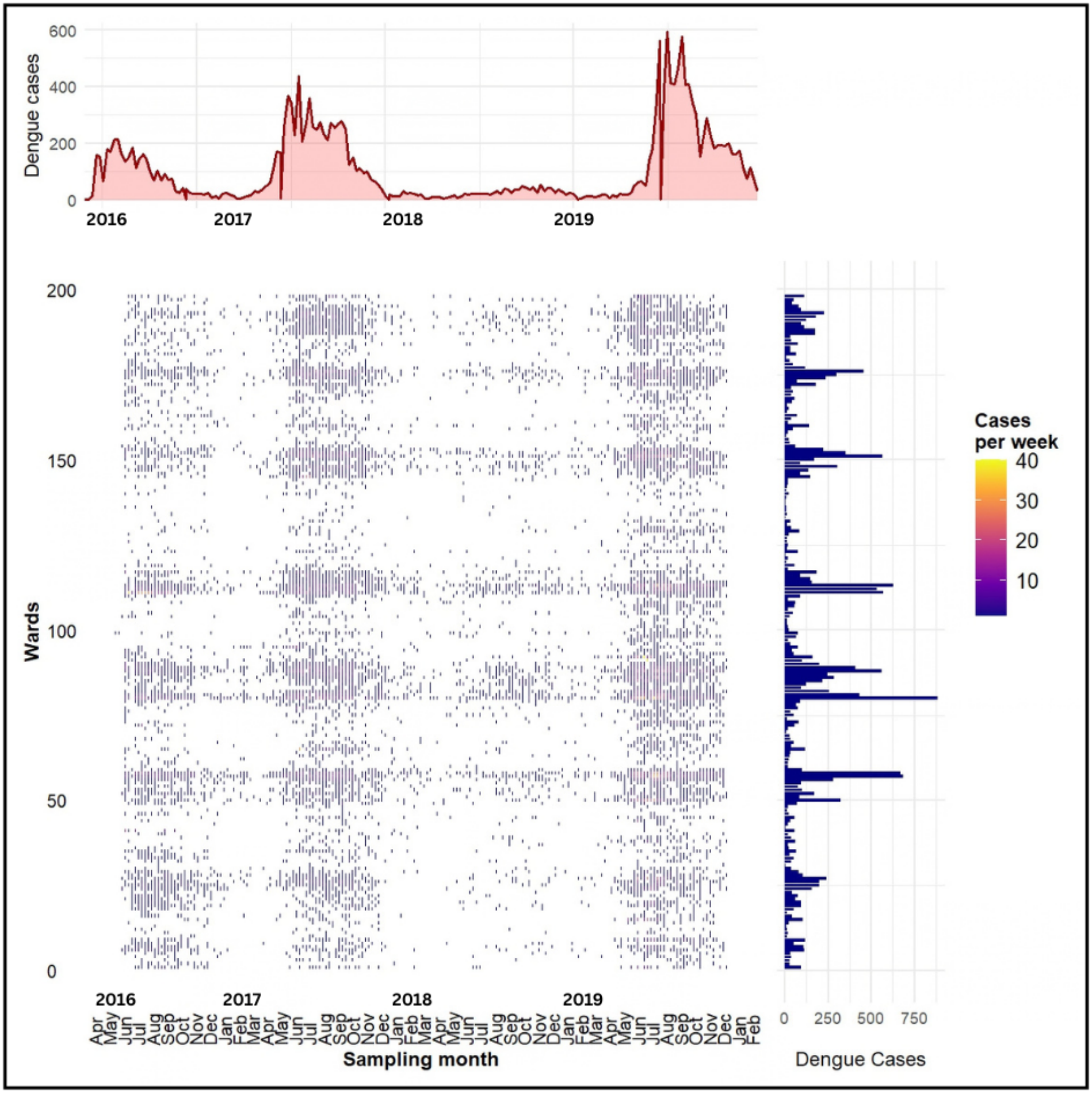
Spatio-temporal distribution of dengue cases in Bengaluru, India, during 2016-2019. Year-wise monthly case counts across the study region (above), year-wise monthly dengue cases across individual administrative wards (heatmap), and cumulative total dengue cases reported within each individual ward throughout the entire study period (right).

### 3.1 Temporal pattern of dengue outbreak

The SARIMA time-series model revealed multiple surges in 2017 and 2019, along with an intermediate surge in 2016 (Figure 2a). The SARIMA time-series model (0,0,2) (1,1,0)_12_ was selected as the optimal model following comparative evaluation across 36 parameter combinations, demonstrating superior statistical validity (Supplementary Table 1). Residual diagnostics via the Ljung-Box test confirmed model adequacy and parameter independence (χ² = 24.7, df = 21, *p* = 0.26), verifying that the residual error structure conforms to pure noise (Supplementary Figure 3). Before the COVID-19 pandemic, the model revealed that the transmission dynamics of dengue cases across 2016-2019 were strongly seasonal; where dengue surge started from March to May, consistently peaks during the monsoon season in July and August then dropping to its lowest levels from December to February (Figure 2a). The overall pattern was similar across 2016, 2017 and 2019, whereas in 2018 a delayed surge in transmission was pronounced. Quarterly dengue cases consistently peaked during the Q3 in 2016, 2017, and 2019, whereas 2018 exhibited an atypical peak in the Q4 (Supplementary Figure 4). During the pandemic, the 2020 model forecast projected continuation of this seasonal trend, albeit at lower magnitude, peaking in July before dropping toward year-end (Figure 2a). Seasonally, cases from 2016-2019 were distributed as follows: 558 cases in Q1, 3,752 in Q2, a peak of 10,997 in Q3, and 4,616 in Q4 (Figure 2b). Sample projections for 2020 estimate a cumulative annual burden of 2,348 cases, following a seasonal cycle with 292 in Q1, 411 in Q2, a monsoon-associated peak of 1,007 in Q3, and 638 cases in Q4 (Figure 2c).

**Figure 2:**
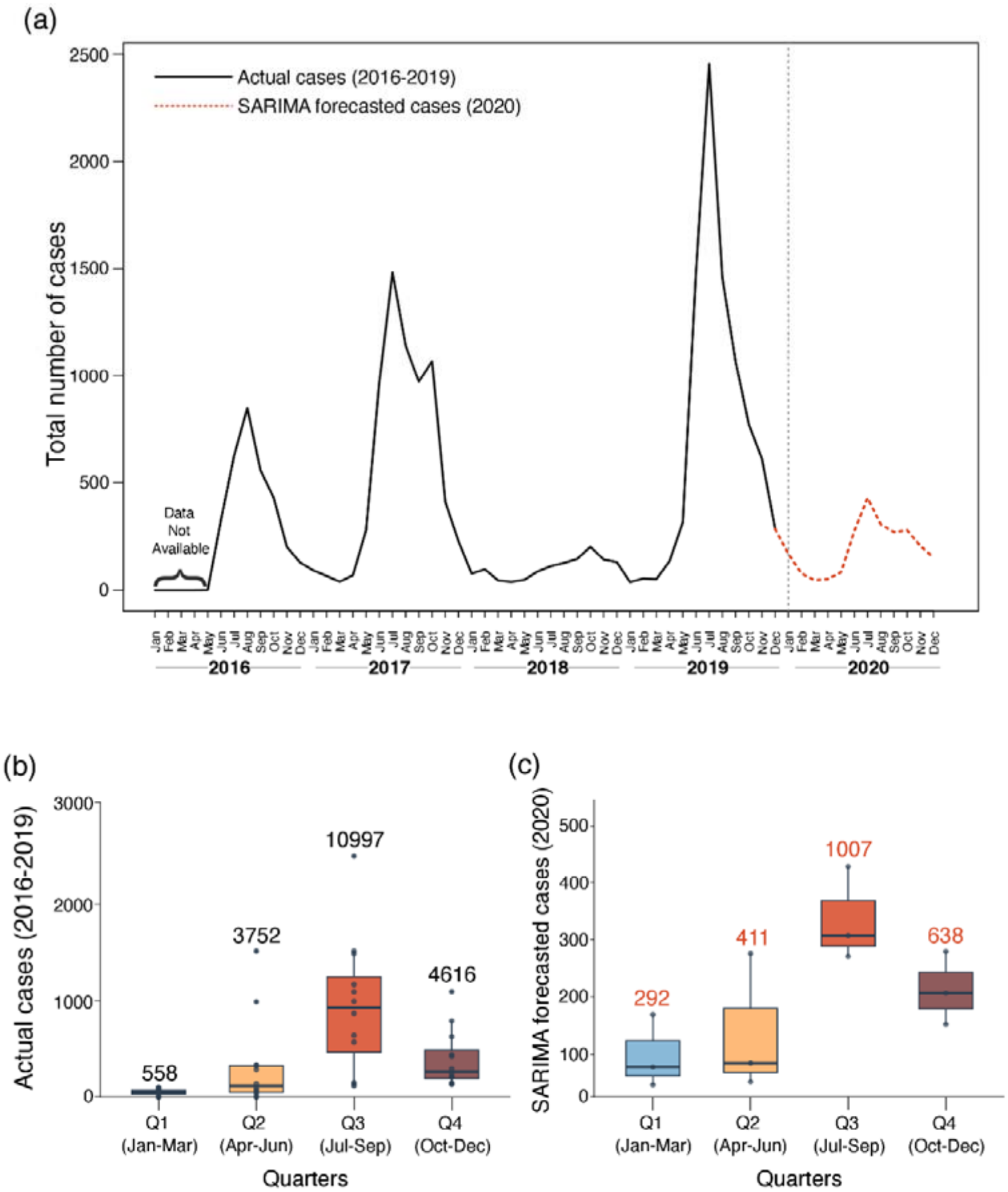
Dengue cases in Bengaluru from 2016-2019 and predictions for 2020 using SARIMA best-fit model. (a) Time series of observed monthly dengue cases from 2016-2019 (black solid line) and SARIMA-predicted cases for 2020 (red dotted line). (b) Quarterly aggregated actual dengue cases observed during 2016-2019; (c) Quarterly aggregated predicted cases for 2020. The analysis was conducted using R (version 4.5.2), and the figure was edited in Inkscape (version 1.4).

### 3.2 Dengue hotspot identification

We used Kulldroff’s scan statistic to identify the location, size and severity of purely spatial and space-time clusters using the number of ward-level dengue cases, population in each ward, and the geo-coordinates of ward centroids. The LLR confirmed the statistical significance of the detected cluster, while the RR demonstrated a fold increase in dengue risk inside the cluster compared to the outside area.

### 3.3 Spatio-temporal cluster detection

Using 2016-2019 dengue case data, the retrospective space-time Poisson analysis identified 19 statistically significant dengue clusters in Bengaluru. A pronounced spatio-temporal dynamic was concentrated in the central-eastern, northern-eastern and southern parts of the city (Figure 3). The most likely cluster, with 1,662 observed cases (175 expected cases) were recorded from January 1, 2019, to December 31, 2019. The clustered covered wards no. 58, 80, 88, 89, 112, and 113 within a radius of 2.1 km. People living within this cluster had 10.27 times higher risk of dengue infection than those outside the cluster (LLR = 2312.02, RR = 10.27, *p* <0.001) (Table 1). The principal secondary cluster occupied the identical wards, spanned exact same radius, and emerged between January 1, 2016, and December 31, 2017 (LLR = 1446.14, RR = 5.34, *p* <0.001) (Table 1). High-burden temporal clustering was primarily concentrated across two major annual windows, persisting from January 1 through December 31 in both 2017 and 2019.

**Figure 3:**
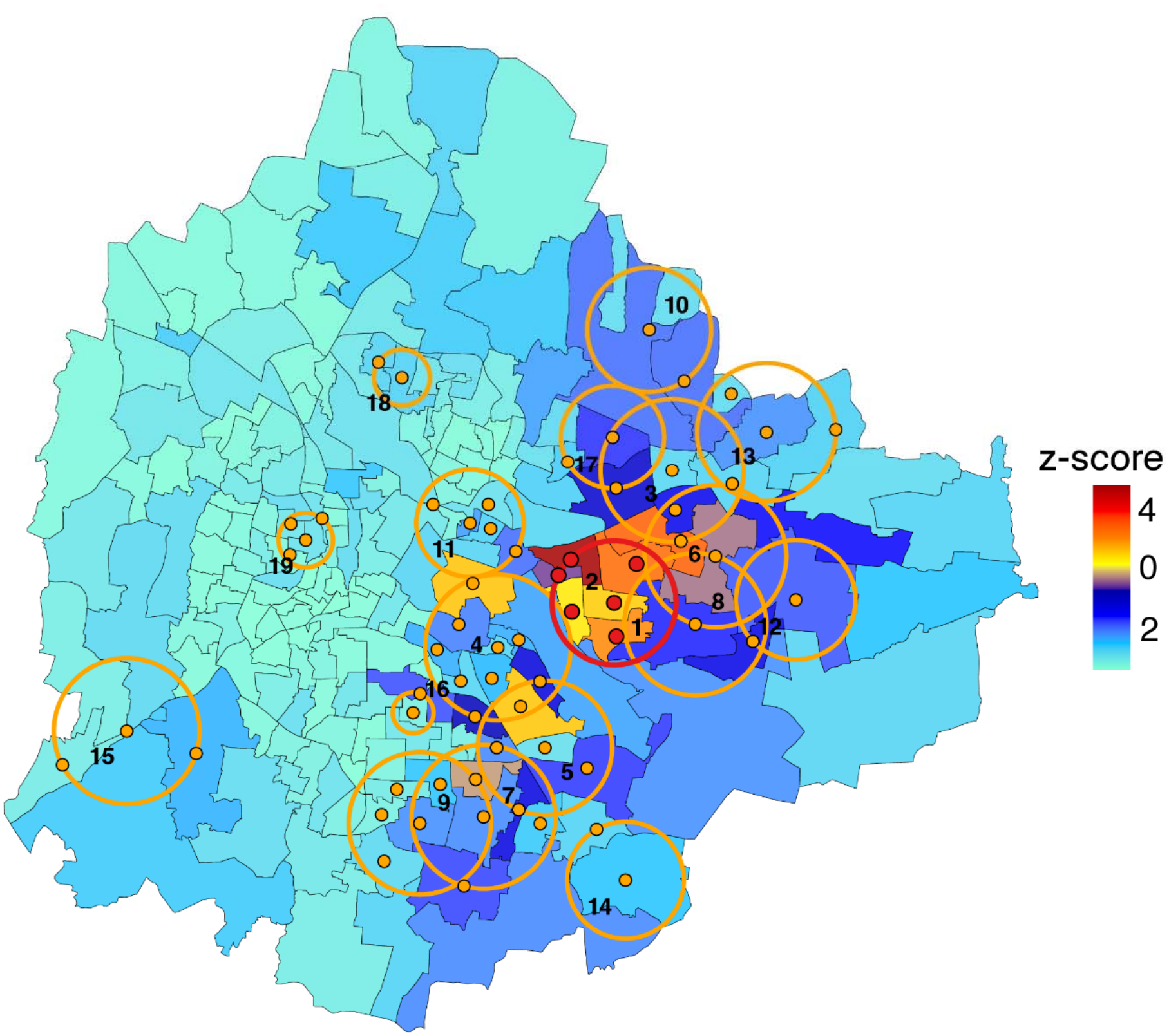
Retrospective space-time cluster analysis of dengue cases in Bengaluru (2016-2019). Location of 19 statistically significant space-time clusters overlaid on ward-level z-scores (Supplementary Figure 1). Circular boundaries (≤ 2.5 km) define the spatial extent of multi-ward space-time clusters, while individual markers represent the locations exhibiting significantly elevated relative risk within each cluster window. Red outlines and markers denote most likely cluster (cluster 1), whereas orange highlights denote secondary clusters (clusters 2-19). Cluster statistics, time frames, and relative risks are detailed in Table 1. Spatial analysis was performed in SaTScan (version 10.3); visualization was done in R (version 4.5.2), with layout finalized in Inkscape (version 1.4).

**Table 1:** Statistically significant space-time dengue clusters in Bengaluru identified via retrospective space-time Poisson scan analysis (2016-2019).

| **Rank** | **Cluster type** | **Time Frames (Dates)** | **Cluster center/radius** | **Observed cases** | **Expected cases** | **LLR** | **RR** | **P-value** | **Wards identified** |
|---|---|---|---|---|---|---|---|---|---|
| 1 | Most likely cluster | 2019/1/1 to 2019/12/31 | (12.9649 N, 77.6512 E) / 2.1 km<sup>2</sup> | 1662 | 174.95 | 2312.02 | 10.27 | < 0.001 | 88, 113, 112, 58, 80, 89 |
| 2 | 1st secondary cluster | 2016/1/1 to 2017/12/31 | (12.9649 N, 77.6512 E) / 2.1 km<sup>2</sup> | 1738 | 350.38 | 1446.14 | 5.34 | < 0.001 | 88, 113, 112, 58, 80, 89 |
| 3 | 2nd secondary cluster | 2019/1/1 to 2019/12/31 | (13.0053 N, 77.6694 E) / 2.43 km<sup>2</sup> | 904 | 153.67 | 866.01 | 6.11 | < 0.001 | 51, 56, 50, 55, 27, 57 |
| 4 | 3rd secondary cluster | 2017/1/1 to 2017/12/31 | (12.9512 N, 77.6148 E) / 2.47 km<sup>2</sup> | 1167 | 284.26 | 785.55 | 4.3 | < 0.001 | 116, 115, 147, 117, 146, 148, 145, 151, 111, 152 |
| 5 | 4th secondary cluster | 2019/1/1 to 2019/12/31 | (12.9207 N, 77.6295 E) / 2.28 km<sup>2</sup> | 741 | 147.24 | 612.66 | 5.19 | < 0.001 | 173, 174, 151, 172, 148, 175 |
| 6 | 5th secondary cluster | 2016/1/1 to 2017/12/31 | (12.9791 N, 77.6829 E) / 2.41 km<sup>2</sup> | 828 | 199.71 | 559.37 | 4.28 | < 0.001 | 81, 57, 56, 87 |
| 7 | 6th secondary cluster | 2017/1/1 to 2017/12/31 | (12.8996 N, 77.6103 E) / 2.44 km<sup>2</sup> | 749 | 181.98 | 500.93 | 4.24 | < 0.001 | 188, 175, 176, 177, 189, 187, 172, 193 |
| 8 | 7th secondary cluster | 2019/1/1 to 2019/12/31 | (12.9583 N, 77.6766 E) / 2.41 km<sup>2</sup> | 435 | 68.45 | 441.29 | 6.47 | < 0.001 | 87, 86, 81 |
| 9 | 8th secondary cluster | 2019/1/1 to 2019/12/31 | (12.8976 N, 77.5903 E) / 2.41 km<sup>2</sup> | 489 | 150.16 | 241.43 | 3.31 | < 0.001 | 187, 186, 178, 177, 195, 188, 176 |
| 10 | 9th secondary cluster | 2016/1/1 to 2017/12/31 | (13.0484 N, 77.6622 E) / 2.11 km<sup>2</sup> | 242 | 85.63 | 95.67 | 2.85 | < 0.001 | 25, 26 |
| 11 | 10th secondary cluster | 2019/1/1 to 2019/12/31 | (12.9892 N, 77.6061 E) / 1.82 km<sup>2</sup> | 318 | 133.36 | 92.57 | 2.41 | < 0.001 | 92, 91, 78, 63, 90 |
| 12 | 11th secondary cluster | 2017/1/1 to 2017/12/31 | (12.9658 N, 77.7081 E) / 2.03 km<sup>2</sup> | 131 | 37.93 | 69.52 | 3.47 | < 0.001 | 85, 86 |
| 13 | 12th secondary cluster | 2017/1/1 to 2017/12/31 | (13.0171 N, 77.6989 E) / 2.35 km<sup>2</sup> | 167 | 77.77 | 38.60 | 2.16 | < 0.001 | 52, 54, 55, 53 |
| 14 | 13th secondary cluster | 2017/1/1 to 2017/12/31 | (12.8803 N, 77.6548 E) / 1.98 km<sup>2</sup> | 109 | 41.59 | 37.72 | 2.63 | < 0.001 | 191, 190 |
| 15 | 14th secondary cluster | 2019/1/1 to 2019/12/31 | (12.9257 N, 77.4985 E) / 2.47 km<sup>2</sup> | 138 | 61.76 | 34.86 | 2.24 | < 0.001 | 198, 159, 160 |
| 16 | 15th secondary cluster | 2019/1/1 to 2019/12/31 | (12.9313 N, 77.5882 E) / 0.69 km<sup>2</sup> | 128 | 56.76 | 32.98 | 2.26 | < 0.001 | 169, 153 |
| 17 | 16th secondary cluster | 2017/1/1 to 2017/12/31 | (13.0155 N, 77.6507 E) / 1.75 km<sup>2</sup> | 153 | 84.21 | 22.69 | 1.82 | < 0.001 | 27, 28, 50 |
| 18 | 17th secondary cluster | 2019/1/1 to 2019/12/31 | (13.0338 N, 77.5847 E) / 0.95 km<sup>2</sup> | 82 | 42.98 | 13.99 | 1.91 | < 0.001 | 20, 19 |
| 19 | 18th secondary cluster | 2019/1/1 to 2019/12/31 | (12.984 N, 77.5546 E) / 0.92 km<sup>2</sup> | 159 | 110.63 | 9.36 | 1.44 | 0.045 | 108, 106, 107, 98 |

### 3.4 Purely spatial cluster detection

The retrospective purely spatial Poisson analysis identified persistent clusters localized predominantly in the central, eastern, and north-eastern sectors of Bengaluru during 2016-2019 (Figure 4). Seasonal variations were prominent in the clustering pattern, where the maximum number of clusters occurred during Q2-Q4.

**Figure 4:**
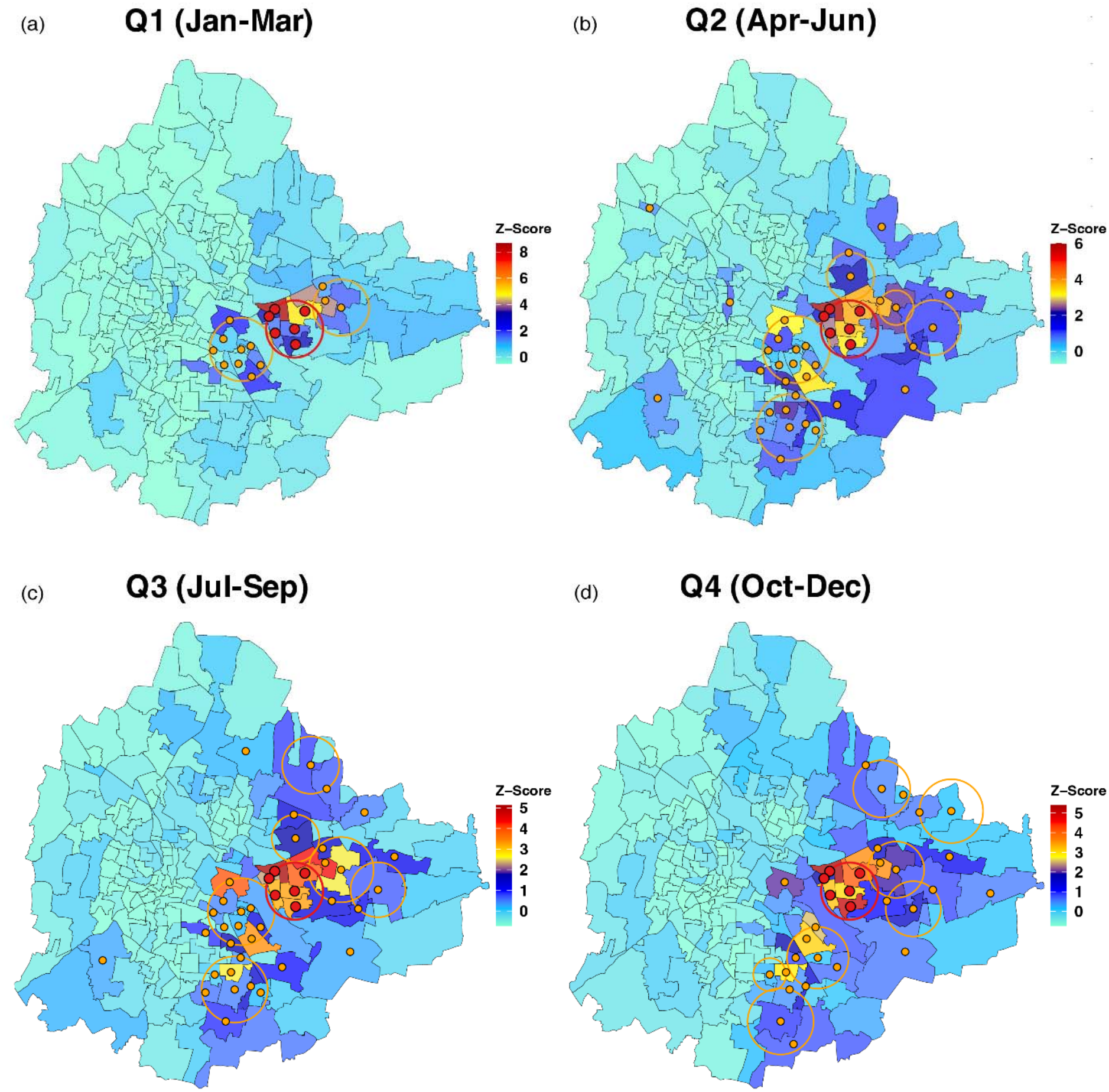
Spatial distribution of purely spatial dengue clusters across aggregated quarterly periods in Bengaluru (2016 to 2019). A total of 43 statistically significant (*p* <0.05) purely spatial dengue clusters appeared throughout the four different quarters during the overall study period (2016-2019): (a) Combined Quarter 1 (3 clusters), (b) Combined Quarter 2 (14 clusters), (c) Combined Quarter 3 (14 clusters), and (d) Combined Quarter 4 (12 clusters). Circular boundaries define cluster size by a 2.5 km maximum radius, and individual markers indicate specific locations exhibiting significantly elevated relative risk. Red outlines and markers denote most likely cluster, whereas orange highlights denote secondary clusters. Underlying maps depict ward-level z-scores for each quarter (Supplementary Figure 1). Cluster statistics are detailed in Table 2. The analysis was done in SaTScan (version 10.3), the figure was produced in R (version 4.5.2), and the figure was edited in Inkscape (version 1.4).

**Table 2:** Purely spatial significant clusters across combined quarterly periods in Bengaluru (2016-2019).

| **Period** | **Rank** | **Cluster type** | **Cluster center/radius** | **Observed cases** | **Expected cases** | **LLR** | **RR** | **P-value** | **Wards Identified** |
|---|---|---|---|---|---|---|---|---|---|
| Total_Q1 | 1 | Most likely cluster | (12.9649 N, 77.6512 E) / 2.1 km<sup>2</sup> | 144 | 19.61 | 178.32 | 9.55 | < 0.001 | 88, 113, 112, 58, 80, 89 |
|  | 2 | 1st secondary cluster | (12.9791 N, 77.6829 E) / 2.08 km<sup>2</sup> | 46 | 8.02 | 43.71 | 6.16 | < 0.001 | 81, 57, 56 |
|  | 3 | 2nd secondary cluster | (12.9512 N, 77.6148 E) / 2.33 km<sup>2</sup> | 65 | 28.44 | 18.46 | 2.46 | < 0.001 | 116, 115, 147, 117, 146, 148, 145, 151, 111 |
| Total_Q2 | 1 | Most likely cluster | (12.9649 N, 77.6512 E) / 2.1 km<sup>2</sup> | 701 | 131.88 | 649.27 | 6.31 | < 0.001 | 88, 113, 112, 58, 80, 89 |
|  | 2 | 1st secondary cluster | (12.9791 N, 77.6829 E) / 1.28 km<sup>2</sup> | 208 | 35.02 | 201.66 | 6.23 | < 0.001 | 81, 57 |
|  | 3 | 2nd secondary cluster | (12.9512 N, 77.6148 E) / 2.47 km<sup>2</sup> | 489 | 214.28 | 139.70 | 2.47 | < 0.001 | 116, 115, 147, 117, 146, 148, 145, 151, 111, 152 |
|  | 4 | 3rd secondary cluster | (12.8996 N, 77.6103 E) / 2.44 km<sup>2</sup> | 357 | 137.18 | 128.46 | 2.77 | < 0.001 | 188, 175, 176, 177, 189, 187, 172, 193 |
|  | 5 | 4th secondary cluster | (12.9658 N, 77.7081 E) / 2.03 km<sup>2</sup> | 117 | 28.59 | 77.51 | 4.19 | < 0.001 | 85, 86 |
|  | 6 | 5th secondary cluster | (12.9998 N, 77.6518 E) / 1.75 km<sup>2</sup> | 120 | 41.11 | 50.51 | 2.98 | < 0.001 | 50, 27 |
|  | 7 | 6th secondary cluster | (12.9145 N, 77.6427 E) / 0 km<sup>2</sup> | 59 | 15.9 | 34.51 | 3.75 | < 0.001 | 174 |
|  | 8 | 7th secondary cluster | (12.9246 N, 77.6891 E) / 0 km<sup>2</sup> | 51 | 13.19 | 31.36 | 3.91 | < 0.001 | 150 |
|  | 9 | 8th secondary cluster | (12.9877 N, 77.7194 E) / 0 km<sup>2</sup> | 49 | 13.44 | 28.00 | 3.68 | < 0.001 | 82 |
|  | 10 | 9th secondary cluster | (13.0327 N, 77.6731 E) / 0 km<sup>2</sup> | 46 | 14.13 | 22.55 | 3.28 | < 0.001 | 26 |
|  | 11 | 10th secondary cluster | (12.9372 N, 77.5905 E) / 0 km<sup>2</sup> | 51 | 23.1 | 12.59 | 2.22 | < 0.001 | 153 |
|  | 12 | 11th secondary cluster | (12.9189 N, 77.5203 E) / 0 km<sup>2</sup> | 37 | 14.96 | 11.53 | 2.49 | < 0.001 | 160 |
|  | 13 | 12th secondary cluster | (12.9827 N, 77.5695 E) / 0 km<sup>2</sup> | 45 | 22.76 | 8.50 | 1.99 | 0.019 | 95 |
|  | 14 | 13th secondary cluster | (13.0451 N, 77.5148 E) / 0 km<sup>2</sup> | 35 | 16.74 | 7.60 | 2.1 | 0.035 | 15 |
| Total_Q3 | 1 | Most likely cluster | (12.9649 N, 77.6512 E) / 2.1 km<sup>2</sup> | 1977 | 386.54 | 1761.87 | 6.02 | < 0.001 | 88, 113, 112, 58, 80, 89 |
|  | 2 | 1st secondary cluster | (12.9791 N, 77.6829 E) / 2.41 km<sup>2</sup> | 976 | 220.32 | 724.13 | 4.76 | < 0.001 | 81, 57, 56, 87 |
|  | 3 | 2nd secondary cluster | (12.9512 N, 77.6148 E) / 2.47 km<sup>2</sup> | 1431 | 628.05 | 407.41 | 2.47 | < 0.001 | 116, 115, 147, 117, 146, 148, 145, 151, 111, 152 |
|  | 4 | 3rd secondary cluster | (12.8996 N, 77.6103 E) / 2.44 km<sup>2</sup> | 946 | 402.06 | 279.71 | 2.48 | < 0.001 | 188, 175, 176, 177, 189, 187, 172, 193 |
|  | 5 | 4th secondary cluster | (12.9998 N, 77.6518 E) / 1.75 km<sup>2</sup> | 351 | 120.48 | 147.27 | 2.98 | < 0.001 | 50, 27 |
|  | 6 | 5th secondary cluster | (12.9658 N, 77.7081 E) / 2.03 km<sup>2</sup> | 251 | 83.8 | 109.43 | 3.04 | < 0.001 | 85, 86 |
|  | 7 | 6th secondary cluster | (12.9877 N, 77.7194 E) / 0 km<sup>2</sup> | 143 | 39.39 | 81.25 | 3.66 | < 0.001 | 82 |
|  | 8 | 7th secondary cluster | (13.0484 N, 77.6622 E) / 2.11 km<sup>2</sup> | 230 | 94.46 | 69.98 | 2.47 | < 0.001 | 25, 26 |
|  | 9 | 8th secondary cluster | (12.9145 N, 77.6427 E) / 0 km<sup>2</sup> | 129 | 46.6 | 49.26 | 2.79 | < 0.001 | 174 |
|  | 10 | 9th secondary cluster | (12.9372 N, 77.5905 E) / 0 km<sup>2</sup> | 124 | 67.72 | 18.87 | 1.84 | < 0.001 | 153 |
|  | 11 | 10th secondary cluster | (13.0171 N, 77.6989 E) / 0 km<sup>2</sup> | 94 | 49.87 | 15.54 | 1.89 | < 0.001 | 52 |
|  | 12 | 11th secondary cluster | (12.9246 N, 77.6891 E) / 0 km<sup>2</sup> | 76 | 38.65 | 14.10 | 1.97 | < 0.001 | 150 |
|  | 13 | 12th secondary cluster | (12.9189 N, 77.5203 E) / 0 km<sup>2</sup> | 77 | 43.84 | 10.26 | 1.76 | 0.004 | 160 |
|  | 14 | 13th secondary cluster | (13.0577 N, 77.6179 E) / 0 km<sup>2</sup> | 69 | 38.42 | 9.87 | 1.8 | 0.006 | 6 |
| Total_Q4 | 1 | Most likely cluster | (12.9649 N, 77.6512 E) / 2.1 km<sup>2</sup> | 863 | 162.25 | 799.84 | 6.31 | < 0.001 | 88, 113, 112, 58, 80, 89 |
|  | 2 | 1st secondary cluster | (12.9791 N, 77.6829 E) / 2.08 km<sup>2</sup> | 294 | 66.34 | 215.83 | 4.66 | < 0.001 | 81, 57, 56 |
|  | 3 | 2nd secondary cluster | (12.9207 N, 77.6295 E) / 2.28 km<sup>2</sup> | 416 | 136.55 | 192.88 | 3.25 | < 0.001 | 173, 174, 151, 172, 148, 175 |
|  | 4 | 3rd secondary cluster | (12.9531 N, 77.6947 E) / 2.04 km<sup>2</sup> | 179 | 61.31 | 75.63 | 3 | < 0.001 | 86, 85, 87 |
|  | 5 | 4th secondary cluster | (12.9095 N, 77.5967 E) / 1.21 km<sup>2</sup> | 145 | 49.75 | 60.86 | 2.98 | < 0.001 | 177, 176 |
|  | 6 | 5th secondary cluster | (12.9708 N, 77.6069 E) / 0 km<sup>2</sup> | 87 | 23.89 | 49.77 | 3.69 | < 0.001 | 111 |
|  | 7 | 6th secondary cluster | (12.8785 N, 77.6042 E) / 2.44 km<sup>2</sup> | 137 | 52.8 | 47.21 | 2.64 | < 0.001 | 193, 192, 188 |
|  | 8 | 7th secondary cluster | (12.9877 N, 77.7194 E) / 0 km<sup>2</sup> | 60 | 16.53 | 34.07 | 3.66 | < 0.001 | 82 |
|  | 9 | 8th secondary cluster | (13.0327 N, 77.6731 E) / 2.11 km<sup>2</sup> | 116 | 56.01 | 24.86 | 2.1 | < 0.001 | 26, 54, 25 |
|  | 10 | 9th secondary cluster | (12.9246 N, 77.6891 E) / 0 km<sup>2</sup> | 42 | 16.22 | 14.25 | 2.6 | < 0.001 | 150 |
|  | 11 | 10th secondary cluster | (13.0179 N, 77.7206 E) / 2.35 km<sup>2</sup> | 69 | 38.33 | 10.00 | 1.81 | 0.004 | 53, 52 |
|  | 12 | 11th secondary cluster | (12.9633 N, 77.7473 E) / 0 km<sup>2</sup> | 41 | 20.48 | 7.98 | 2.01 | 0.026 | 84 |

For the quarterly-basis 4-year aggregated data, the most likely cluster was anchored by wards numbers 58, 80, 88, 89, 112, and 113 (Table 2). Within this primary hotspot, observed cases escalated from 144 in Q1 to 701 in Q2, peaked in Q3 with 1977 cases, and remained elevated in Q4 with 863 cases within a radius of 2.1 km^2^. People living within this cluster had relative risk of 6.02 to 9.55 times higher risk of dengue infection than those living outside the cluster (Table 2). Directly adjacent to the primary cluster, the secondary clusters were continuously centered around ward numbers. 56, 57, 81, and 87 across all quarters (Table 2). These areas showed maximum relative risk of 6.23 during Q2.

As the season transitioned from the dry period (Q1) toward the monsoon and post-monsoon phases (Q2 to Q4), the clusters expanded, connecting previously disconnected southernmost and north-eastern transmission zones into contiguous risk corridors (Figure 4b-d). This geographical expansion, however, diluted the relative risk intensity, indicating a trade-off between spatial spread and risk concentration (Table 2). From Q2 to Q4, northern wards (6, 25) recorded lower relative risk (1.6-2.47), and peripheral fringe wards (26, 82, 84, 150) also demonstrated similar risk (1.81-3.91).

Longitudinal evaluation across the yearly quarters revealed considerable inter-annual variation in transmission magnitude, although the spatial trajectory of cluster emergence remained conserved (Supplementary Figure 5). With the seasonal progression, eastern wards consistently exhibited a higher number of clusters, while western wards appeared with fragmented clusters. In Q1, significant clusters were tightly restricted to small, isolated pockets, predominantly in the central-eastern parts. By Q2, new clusters expanded eastward and south-eastward. In Q3 and Q4, contiguous sets of clusters dominated the eastern side, and with secondary clusters consistently formed in northern and southern peripheries. The central-eastern belt consistently served as the primary cluster across all yearly quarters (Supplementary Figure 5; Supplementary Table 2).

### 3.5 Spatial autocorrelation

#### Global Moran’s I

Using 2016-2019 quarterly data, the spatial autocorrelation was estimated using Global Moran’s *I* statistics, where values ranged from 0.443 to 0.609 (*p*<0.001), revealing positive spatial autocorrelation across all four quarters (Figure 5a-e). This confirms that dengue distribution in Bengaluru is not randomly distributed but highly clustered in space. We identified similar values in the year-wise analyses for each quarter (Supplementary Figure. 6-9). The Global Moran’s *I* value consistently centered around 0.50 indicating a robust and stable positive spatial dependency except for a few quarters (Q1-Q2 in 2016 and 2018 and Q1 in 2019) which exhibited moderate spatial dynamics (Supplementary Figure. 6-9).

**Figure 5:**
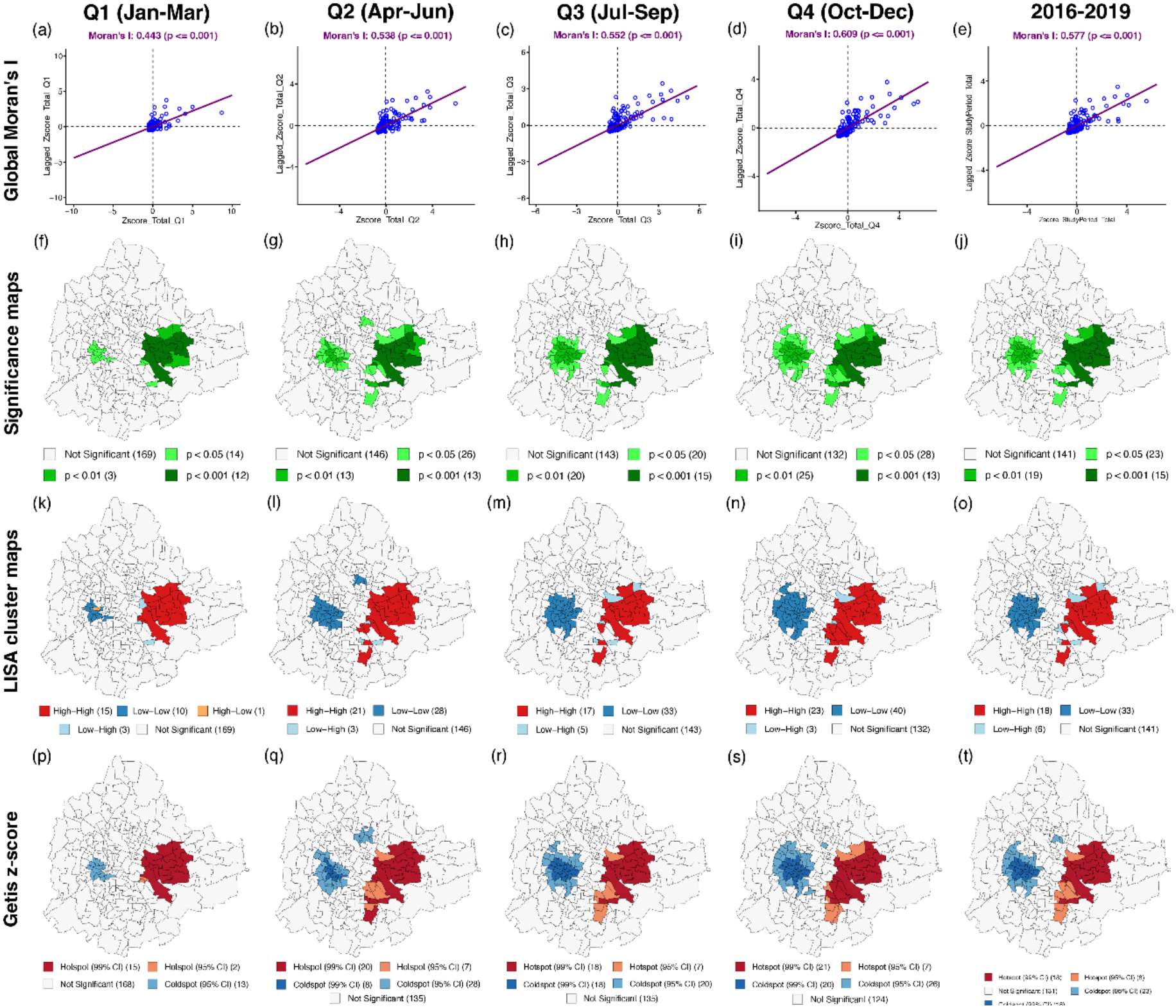
Spatial autocorrelation and hotspot dynamics of dengue in Bengaluru across combined seasonal quarters (Q1-Q4, 2016-2019). Local and global spatial patterns of autocorrelation across Quarter 1 (Q1) through Quarter 4 (Q4). Row 1: Global Moran’s I scatterplots (a-e) showing global spatial autocorrelation coefficients. Row 2: LISA significance maps (f-j) based on 999 Monte Carlo permutations (*p* ≤ 0.001, 0.001 < *p* ≤ 0.01, 0.01 < *p* ≤ 0.05, and Not Significant). Row 3: LISA spatial cluster typologies (k-o) depicting High-High hotspots, Low-Low coldspots, Low-High, and High-Low spatial outliers. Row 4: Getis-Ord G_i_^*^ local statistics identifying statistically significant hotspots (z ≥ 1.96, *p* ≤ 0.05) and coldspots (z ≥ −1.96, *p* ≤ 0.05) at the 95% confidence level (p-t). Ward counts for each categorical designation are provided in parenthetical legend keys. The analysis and visualization were performed in R (version 4.5.2), and the figure was edited in Inkscape (version 1.4).

#### Local Moran’s I

Local Indicators of Spatial Association (LISA) revealed all five types of spatial autocorrelation (Figure 5k-o) based on the significance maps (Figure 5f-j). Considering both combined and year-wise quarterly data, more than 65% of administrative units (wards) were classified as statistically insignificant, i.e. not clustered, underscoring well-defined boundaries separating hotspots or coldspots and adjacent lower-risk zones. LISA identified the largest concentration of wards with high values of the dengue clusters (positive autocorrelation, high-high type) concentrated in the central-eastern and south-eastern wards (Figure 5k-o; Supplementary Figures 6-9). The largest concentration of wards with low values (positive autocorrelation, type “low-low”) was observed mainly in western Bengaluru. The other two categories, “low-high” and “high-low” were sporadic (Figure 5k-o; Supplementary Figures 6-9).

#### Getis-Ord G_i_^*^

To characterize the concentration of dengue transmission risk and to identify ‘hotspot’ areas, we also tested the spatial patterns of dengue using the Getis-Ord local statistics. For this hotspot analysis, we considered administrative units that achieved a Getis-Ord G_i_* z-scores in the interval (−1.96 to +1.96) to be statistically insignificant. Regardless of combined or individual quarterly analysis, over 60% of the wards fell into the statistically insignificant category. The hotspots consistently appeared in central-eastern and south-eastern Bengaluru, and coldspots appeared in the western wards (Figure 5p-t; Supplementary Figures 6-9). In the aggregated multi-year quarterly analysis, the number of hotspot wards peaked during Q2-Q4 (27 in Q2, 25 in Q3, and 28 in Q4), covering approximately 14% of the city (Figure 5). Throughout the analytical periods, Getis-Ord “hotspots” (and “coldspots”) mirrored the LISA “high-high” (and “low-low”) clusters (Figure 5; Supplementary Figures 6-9).

### 3.6 Validation of the hotspot analysis

Sensitivity and specificity were calculated to assess the agreement between purely spatial cluster and Getis-Ord G_i_* detected hotspots, treating Getis-Ord G_i_* as the reference standard. Overall Bengaluru scale across the four quarters, sensitivity ranged from 0.46 to 0.61, and specificity ranged from 0.93 to 0.96 (Supplementary Table 3). The mean sensitivity was 0.52, and the mean specificity was 0.95, indicating moderate agreement in hotspot detection and high agreement in the identification of non-hotspot wards. Based on the Getis-Ord G_i_* results (reference standard), each of the hotspot wards was classified according to the number of quarters it was identified as a hotspot over the cumulative 4-year quarterly study periods (Supplementary Table 4). Wards that were flagged as persistent hotspots if dengue transmission sustained more than two quarters, while those marked as sporadic hotspots if two or fewer quarters were found with dengue transmission (Supplementary Table 4). A contiguous set of areas in the central-southern-eastern side of Bengaluru, encompassing twenty-five wards of persistent hotspots and three wards as sporadic hotspot were identified (Figure 6a).

**Figure 6:**
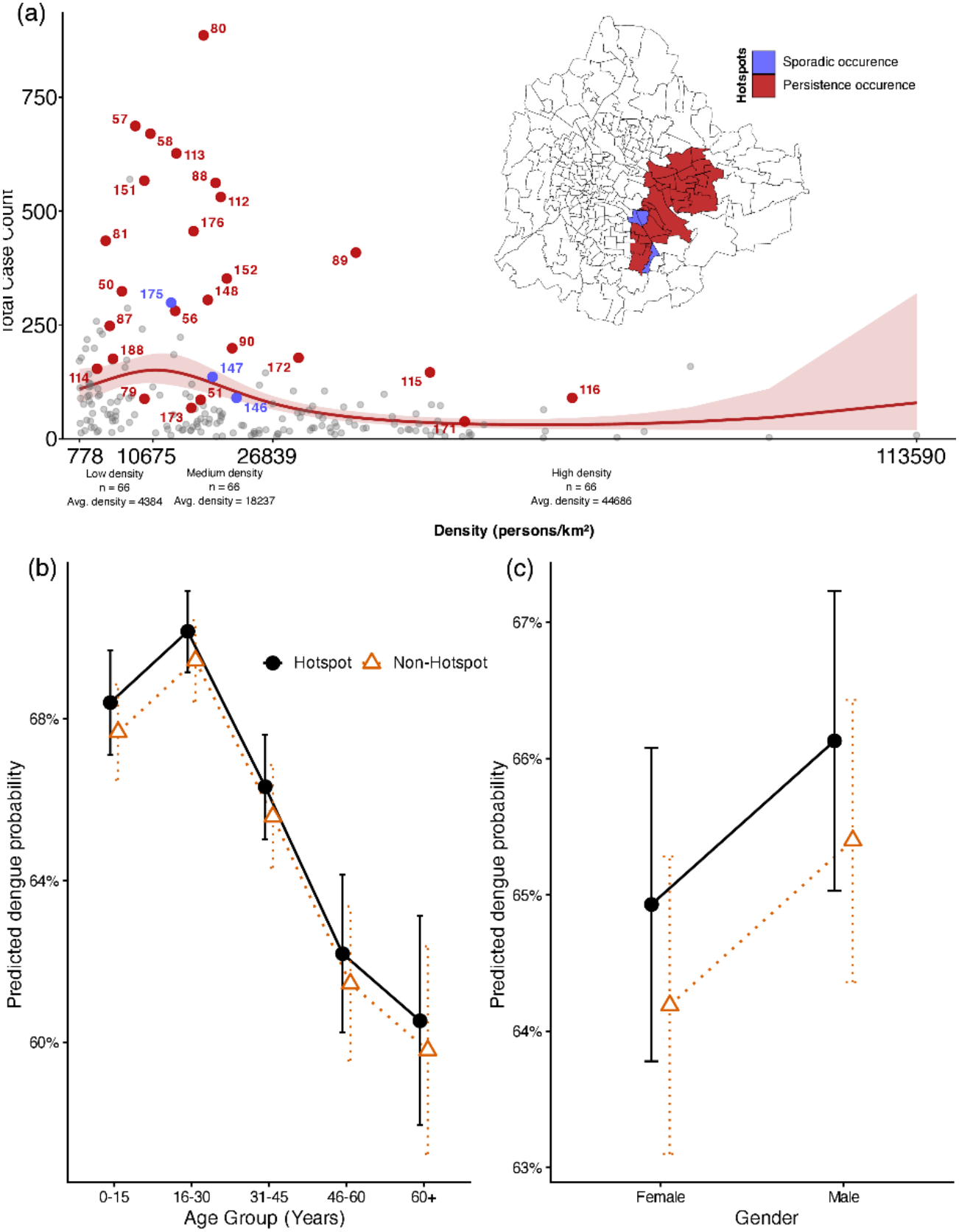
Demographic drivers of dengue cases. (a) Observed ward-level total dengue case counts (2016-2019) plotted against population density with model-predicted fit (red line; negative binomial spline, 3 degrees of freedom) and 95% CI (shaded band). Points represent individual wards (n = 198), with red points highlighting wards (n = 25) exhibiting persistent dengue hotspots, blue dots (n = 3) representing wards with sporadic dengue hotspots (Supplementary Table 4). The average population density of Bengaluru was estimated to be 22,436 inhabitants/km^2^ using 2011 census data. Median ward size area was 1.68 km^2^ and population density showed substantial heterogeneity (range: 778 - 1,13,590 inhabitants/km^2^), with a median of 17,608 residents/km². Total 198 wards were split into three equal density tiers (n = 66 wards per density group). The Bengaluru map with highlighted wards depicts persistent and sporadic dengue hotspots. (b) Model-predicted probability of dengue occurrence across five age groups, comparing hotspot (solid black circles and lines) versus non-hotspot zones (orange open triangles and dotted lines). (c) Model-predicted probability of dengue occurrence by gender (female versus male) across hotspot versus non-hotspot zones. Points and error bars represent estimated marginal probabilities and 95% confidence intervals derived from the multivariable mixed-effects Poisson regression model. Analyses were conducted in R (version 4.5.2), and figures were finalized in Inkscape (version 1.4).

### 3.7 Population-level factors

The first model using additive negative binomial model, ward population density showed a significant association with dengue case counts (*p* < 0.001), while ward area was not significant (*p* = 0.118) and did not improve model fit (LRT; *p* = 0.15). A spline-based model exhibited a non-linear relationship between density and case count (ΔAIC = 7.94) (Figure 6a), revealing wards between 7,529 to 14,613 persons/km² population density had high dengue cases with peak transmission predicted at 11,052 persons/km^2^.

Our second population-level comparison between age group, gender, and area (hotspot vs non-hotspot wards confirmed through sensitivity and specificity analyses) demonstrated additive model performed better than the interactive model (ΔAIC = 20.49, LRT χ² (4) = 5.51, *p* = 0.96) (Supplementary Table 5.1). Wald chi-square tests revealed a highly significant overall effect of age group (χ² (4) = 107.45, *p* < 0.001; Supplementary Table 5.2) and a significant effect of gender (χ² (1) = 4.86, *p* = 0.03), whereas the overall difference between hotspot and non-hotspot areas was not statistically significant (χ² (1) = 1.67, *p* = 0.28) (Figure 6b, c; Supplementary Table 5.2). Predicted dengue probabilities across demographic subsets showed that disease occurrence peaked consistently among young adults aged 16−30 years and declined progressively in older cohorts (Figure 6b; Supplementary Table 5.3). Dengue case records across 2016-2019 demonstrated 16−30 age cohort consistently accounted for the largest annual burden (37.4% − 45.4%), followed by children aged 0-15 years (19.2% − 28.8%), whereas older adults (>60 years) represented the smallest demographic share (<8% annually) (Supplementary Figure 10). Independent evaluation across sex demonstrated significant variations between males and females (Supplementary Table 5.4), although the effect remained parallel across hotspot vs non-hotspot wards (Figure 6c; Supplementary Table 5.5, Supplementary Table 5.6).

## 4. Discussion

Our study aims to assist public health officials in Bengaluru by demonstrating how analyzing ward-level dengue burden, derived from passive surveillance data, can identify hotspots. Using three analytical methods, we found significant spatiotemporal clustering of dengue transmission within Bengaluru. Analyzing retrospective surveillance data can help prioritize areas for intervention, which is particularly important within Bengaluru’s ward-based urban governance framework. This approach allows for localized public health interventions and resource allocation to target epidemic hotspots that may serve as transmission foci for *Aedes*-borne viruses.

We observed an annual surge in dengue cases starting in early June with the onset of pre-monsoon showers, leading to a rise in cases between July and September. The increase in *Aedes* indices corresponded to a seasonal rise in larval prevalence, mirroring the increase in dengue cases in the city [39]. The dry season typically extends from January to May; however, localized thunderstorms occurring between March and May often trigger the early emergence of *Aedes* mosquitoes and evidence of dengue transmission in the dry period (January-March) in densely populated urban environments. Understanding DENV epidemiology requires viromics data from both human and mosquito populations to explain localized and unseasonal outbreaks. Beyond seasonal peaks, our analysis revealed triennial dengue peaks and decline in the total number of dengue cases from 3,121 cases in 2016, 6,281 in 2017, 1,253 in 2018, and 8,728 in 2019. DENV epidemiology is driven by cyclical serotype and lineage replacements occurring every 2–4 years, primarily regulated by population-level herd immunity and antibody selection pressure [62]. These oscillatory dynamics in dengue peaks and distribution aligns with previous reports from Nepal [63], Cuba [64], and Brazil [65]. Uppoor *et al*. [40] also reported a potential shift in serotype dominance from DENV-4 to DENV-3 in Bengaluru in 2024, where DENV-4 was previously predominant.

Arbovirus epidemiology lacks efficient surveillance systems that predict accurate outbreak signals [66]. Nevertheless, identifying high-risk transmission areas, or “hotspots,” is crucial for *Aedes* control programs. This identification can help develop a framework for risk stratification [67]. To address this, we employed a simple and robust methodology to detect spatial patterns of cases using ward-level data. The calculation of z-scores, combined with the local spatial statistics Getis-Ord *Gi\**(d) and SaTScan analyses, unveiled consistent spatial trends in Bengaluru. To account for potential annual variations in dengue outbreak patterns, we validated our data using both quarterly and combined four-year analyses to capture sufficient variability in transmission. Additionally, we used yearly datasets and statistically validated the occurrence of hotspots during non-seasonal periods and years with low dengue occurrence. Using z-scores rather than raw counts or traditional incidence rates neutralises the small-number problem and avoids reliance on outdated 2011 census data, aligning with established operational vector control stratification protocols [49,50].

The sensitivity between purely spatial SaTScan detected high-likelihood clusters and the hotspots identified using Getis-Ord analysis not only strengthens the internal validity of our findings, but it also acts as a guide for the local municipal government to understand the typical areas where the dengue risk is highest. The complementary use of these methods is proven beneficial when data structure is sparse or underdeveloped, and prior knowledge of spatial structure is limited in the context of landscape ecology [68]. While the SaTScan analysis depends on case count and population data, the Getis-Ord analysis found to be a reliable estimate to detect hotspot as it is independent of skewed population across a metropolitan area. Twenty-five contiguous wards exhibited absolute dengue persistence throughout most of the quarters (Supplementary Table 4). Year-round surveillance in hyper-endemic wards can yield maximum return on investment for disease reduction. Given the persistence and epidemiological significance of transmission hotspots during outbreaks, deploying proactive, sustained interventions in these zones prior to peak transmission periods can be highly effective. Disaggregating the four-year aggregate into individual quarterly periods necessarily attenuated absolute case counts; yet, real-time surveillance can allow municipal health authorities to identify and respond to emerging hotspots early, before transmission peaks in Q3 (July-September) and spreads into neighboring wards. Our analysis shows that in some wards, up to 80% of reported cases are concentrated in approximately 30% of the area. This finding is in line with patterns seen in Mexico, Peru and Delhi [51, 69], particularly valuable for defining the temporal and spatial persistence of hotspots, allowing for more efficient and effective *Aedes*-borne surveillance and control. For example, in 2024, PCR-based virus surveillance of *Aedes* species from hotspot areas detected DENV-3 and DENV-4 (Ishtiaq F. unpublished). The proximity and adjacency of these wards suggest a shared micro-environment, making them critical hotspots for continuous transmission.

Our study has significant policy relevance and public health implications. One of the limitations of our study, and of dengue prevention and control in the city is that dengue estimates are based solely on symptomatic cases. We lack DENV serotype data from human cases because current reliance on ELISA-based testing often underestimates disease prevalence and cannot differentiate between DENV serotypes [41]. While dengue elimination is challenging, the goal should be to reduce year-round incidence rates to match the lower baselines typically observed during the dry season. Using this approach, we recommend active and continuous vector surveillance in ward numbers 58, 80, 88, 89, 112, and 113, which consistently emerged as primary dengue hotspots. Subject to resource availability, surveillance should expand to other hotspot wards prior to the onset of the monsoon. This approach makes it logistically feasible to implement interventions that would otherwise be impossible for an entire city due to resource limitations.

High human population density is often reported as a key predictor of urban dengue transmission [38]; yet, our results revealed a nuanced pattern, with a non-linear rather than monotonically increasing density-case relationship. Our findings of peak incidence in low-to-medium density wards, rather than the highest-density wards, align with prior evidence identifying a narrow critical density range (∼3,000-7,000 persons/km²) associated with peak dengue risk [70]. This can be largely attributed to infrastructural differences. Specifically, higher-density urban cores tend to have more consistent piped water supply, reducing reliance on open water storage containers that serve as primary breeding sites for *Ae. aegypti*, whereas moderately dense, transitional areas often lack this infrastructure despite substantial human presence [38]. The male predominance in dengue cases, particularly in the 16–30-year-old group, is consistent with prior evidence from Asian countries [71]. Male-female differences in health-service use have been suggested to partly explain reported case discrepancies [71] Notably, sex bias in dengue is not uniform across past studies; severe dengue tends to be female-biased, suggesting that exposure-driven male excess may coexist with an immunological or care-related female disadvantage in disease severity [72, 73].

Future research should focus on the field assessment of costs, the epidemiological effects of spatially focused interventions in *Aedes*-borne disease hotspots, and socio-ecological parameters (e.g., water supply, water storage practices) along with mosquito density data to provide robust mechanistic inference of dengue drivers at a city-wide level.

## Data Availability

All data produced in the present study are available upon reasonable request to the authors

## Acknowledgements

This study was funded by Tata Trusts support to Tata Institute for Genetics and Society (TIGS). We sincerely thank Bruhat Bengaluru Mahanagara Palike for providing access to dengue data.

